# EspC-specific CD4 T cell responses in healthcare workers with sustained occupational exposure to *Mycobacterium tuberculosis*

**DOI:** 10.64898/2026.11.30.26369152

**Authors:** Riyaadh Ahmed, Rubina Bunjun, Nomawethu Masina, Avuyonke Balfour, Abuele Bekiswa, Ziyaad Valley-Omar, Charlotte Schutz, Graeme Meintjes, Muki S. Shey, Catherine Riou, Wendy A. Burgers

## Abstract

Tuberculosis (TB) resisters remain persistently negative by the tuberculin skin test (TST) and IFN-γ release assay (IGRA) despite sustained *Mycobacterium tuberculosis* (Mtb) exposure. In healthcare workers with sustained occupational exposure in Cape Town, South Africa, we quantified CD4+ T cell responses to Mtb proteins ESAT-6 and CFP-10 (“EC”), included in the IGRA, and EspC, EspF and Rv2348-B (“EER”), which the IGRA does not contain. Using the combined EC and EER peptides, Mtb-specific CD4+ T cells were detected in 89% (24/27) of TST-IGRA- participants when five cytokines were tested, with 59% (16/27) producing IFN-γ. Among 14 participants tested with separate peptides, four responded to EER in the absence of EC. Confirmed responses mapped to a single region of EspC, also recognized in an independent IGRA+ cohort. These findings suggest that individuals classified as TB resisters can exhibit T cell sensitization to Mtb antigens that are not included in the standard IGRA.

## INTRODUCTION

Tuberculosis (TB), caused by *Mycobacterium tuberculosis* (Mtb), remains a leading cause of morbidity and mortality worldwide, with an estimated 1.13 million deaths recorded in 2025. In the same year, 88% of incident cases occurred across the top 30 high TB burden countries, including South Africa^1^. Protective immunity to Mtb infection is complex and involves both innate and adaptive immune mechanisms^2–4^. Central to this protection is the production of IFN-γ by antigen-specific CD4+ T cells, which activates macrophage antimicrobial functions and contributes to the control of Mtb^3^. Its importance for the control of established infection is demonstrated by the increased susceptibility to progressive disease in IFN-γ-deficient mice^5,6^ and people with inborn errors in IFN-γ signaling^7^. Whether IFN-γ is required to prevent infection from becoming established is less clear, particularly since infection is defined by an IFN-γ-based test; IFN-γ responses have not predicted protection in vaccine trials^8^, and CD4+ T cells can restrict Mtb growth independently of IFN-γ^9,10^. Understanding immune mechanisms that mediate protection against Mtb infection is critical for vaccine development. Bacillus Calmette–Guérin (BCG), the only licensed TB vaccine, provides effective protection against severe forms of paediatric TB but shows inconsistent efficacy against pulmonary TB in adults and adolescents^11–14^. This underscores the need to understand the immune mechanisms that prevent infection, to guide the development of more effective TB vaccines.

A subset of individuals living in high burden TB settings, termed “resisters”, remain persistently negative by the tuberculin skin test (TST) and IFN-γ release assay (IGRA) despite prolonged exposure to Mtb^15^. Epidemiological studies have consistently identified this phenotype in populations with high TB exposure, such as mine workers, healthcare workers and household contacts in high burden settings^16–23^. The immunological basis of TB resistance is poorly understood, and may involve both innate and adaptive immune mechanisms. Monocytes and alveolar macrophages from resisters differ from infected individuals in transcriptional profiles, subset composition and inflammatory phenotype^24–26^. With respect to adaptive immunity, resisters from Ugandan and South African cohorts demonstrated reduced Mtb-specific IFN-γ expression by CD4 T cells and enhanced Mtb-specific humoral responses^15,27,28^. Moreover, Mtb-specific CD4 T cells from resisters were reported to have an enrichment of genes associated with a Th17 transcriptional programme^29^. These observations suggest that TB resisters may mount IFN-γ-independent Mtb-specific T cell response, raising the possibility that their lack of TST and IGRA reactivity reflects the nature of the immune response, rather than an absence of Mtb-specific immunity. Whether these mechanisms contribute to protection against TB remain to be established.

An alternative explanation for the persistent test negativity has received comparatively less attention: the possibility that exposed individuals recognize Mtb antigens not assessed by standard IGRAs. The IGRA measures IFN-γ release in response to peptides from only two out of approximately 4,000 proteins encoded by Mtb: ESAT-6 and CFP-10^30,31^. A negative result therefore only establishes the absence of measurable IFN-γ to these two antigens, but does not exclude recognition of other Mtb antigens^32^. EspC (Rv3615c) in particular is recognised as frequently as ESAT-6 and CFP-10 in latent infection and active disease^33,34^. EspC, EspF and Rv2348-B have been combined with CFP-10 in an ESAT-6-free IGRA, developed to distinguish infection from vaccine-induced responses in trials of TB vaccines that include ESAT-6^34,35^. Responses to these antigens, which are not recognised in BCG-vaccinated individuals, have not been examined in exposed individuals who are negative by both TST and IGRA^34,36^.

We therefore investigated whether healthcare workers with sustained occupational exposure to Mtb who were negative by both the TST and the IGRA at enrolment have detectable Mtb-specific CD4 T cell responses, including Mtb antigens not included in the IGRA and cytokine responses not measured in IGRA. We measured responses to ESAT-6, CFP-10, EspC, EspF, and Rv2348-B in whole blood and peripheral blood mononuclear cells (PBMC) from IGRA-positive and IGRA-negative healthcare workers at TB hospitals in Cape Town, South Africa.

## RESULTS

### Healthcare worker cohort

We investigated Mtb-specific CD4+ T cell responses in TST and IGRA positive (IGRA+; n=27) and TST and IGRA negative (IGRA-; n=27) healthcare workers (HCWs) recruited from TB hospitals in Cape Town, South Africa. Clinical characteristics of this cohort are described in **Table 1**. The median age was 37 years in both groups, and most participants were female, (70%, 19/27 in the IGRA+ group and 89%, 24/27 in the IGRA- group). Amongst the IGRA+ group, the median TST induration was 15 mm (interquartile range (IQR): 11-19.5) and median IGRA result was 5.1 IU/ml (IQR: 1.6-8.5); both test results were negative in the IGRA- group. A BCG scar was reported in 81% (22/27) of IGRA+ and 74% (20/27) of IGRA- participants. All participants had been employed at a TB hospital for at least 5 years, with 11% (3/27) of IGRA+ and 18% (5/27) of IGRA- participants having been employed for more than 10 years.

**Table 1:** Clinical characteristics of the healthcare worker cohort.

|  | IGRA+ | IGRA- |
|---|---|---|
| Sample Size (n) | 27 | 27 |
| Age (years)* | 37 (33-44) | 37 (32-45) |
| Gender [n (% Female)] | 19 (70%) | 24 (89%) |
| BCG Scar [n(%)] | 22 (81%) | 20 (74%) |
| TST (mm)* | 15 (11-19.5) | 0 (0) |
| IGRA (IU/ml)* | 5.1 (1.6-8.5) | 0 (0) |
| Estimated TB Exposure (years) [n (%)]<sup>+</sup> |  |  |
| *5-10 years* | 24 (89%) | 22 (81%) |
| *>10 years* | 3 (11%) | 5 (18%) |

\*IQR and Median, <sup>+</sup>Number of years employed at TB hospital.
TST: Tuberculin Skin Test, IGRA: IFN- γ Release Assay, IU: International Unit.

### Most healthcare workers mount Mtb-specific CD4 T cell responses despite negative TST and IGRA

We first compared CD4+ T cell production of IFN-γ, IL-2, TNF-*α*, IL-17 and IL-22 between IGRA- and IGRA+ participants. Whole blood was stimulated with either a pool of 64 peptides spanning immunogenic regions of five Mtb proteins (ESAT-6, CFP-10, EspC, EspF and Rv2348-B) or Mtb lysate, followed by intracellular cytokine staining and flow cytometry (**Figures 1A and 1C; Figure S1**). Notably, despite their TB resistor status, 89% (24/27) of IGRA-TST- participants exhibited a detectable CD4+ T cell response to the Mtb peptide pool (**Figure 1B**). IFN-γ responses were detected in 59% (16/27) of IGRA- participants, while TNF-*α* and IL-2 responses were detected in 85% (23/27) and 78% (21/27), respectively. Eight IGRA- participants exhibited a detectable TNF-*α* or IL-2 response in the absence of IFN-γ production. By contrast, all IGRA+ participants responded to the Mtb peptide pool, with a median IFN-γ response approximately 14-fold higher compared to the IGRA- participants ( 0.42% vs 0.03%). Of note, neither the proportion nor the magnitude of IL-17 or IL-22 response differed between the two groups. Mtb lysate was included as a broader measure of Mtb immunity, as it contains a complex mixture of components, including proteins, lipids and glycolipids, some of which are shared with BCG and other mycobacteria. In response to lysate, 96% (26/27) of IGRA- participants had a detectable CD4+ T cell response, and 93% (25/27) produced IFN-γ (**Figure 1D**). Because lysate contains lipids and glycolipids that can activate innate cells, there is also the potential for antigen-independent (bystander) T cell activation^37,38^. Thus, responses to lysate may not be necessarily reflect Mtb-specific T cell recognition. As previously reported by our group^39,40^, IL-22 was not detectable in response to Mtb peptides but was readily detectable in response to Mtb lysate (**Figures 1B and 1D**). Overall, these data suggest that some individuals who are IGRA- may nevertheless have detectable T cell responses to Mtb antigens, highlighting the possibility that IGRA testing does not capture all instances of Mtb sensitization.

**Figure 1.**
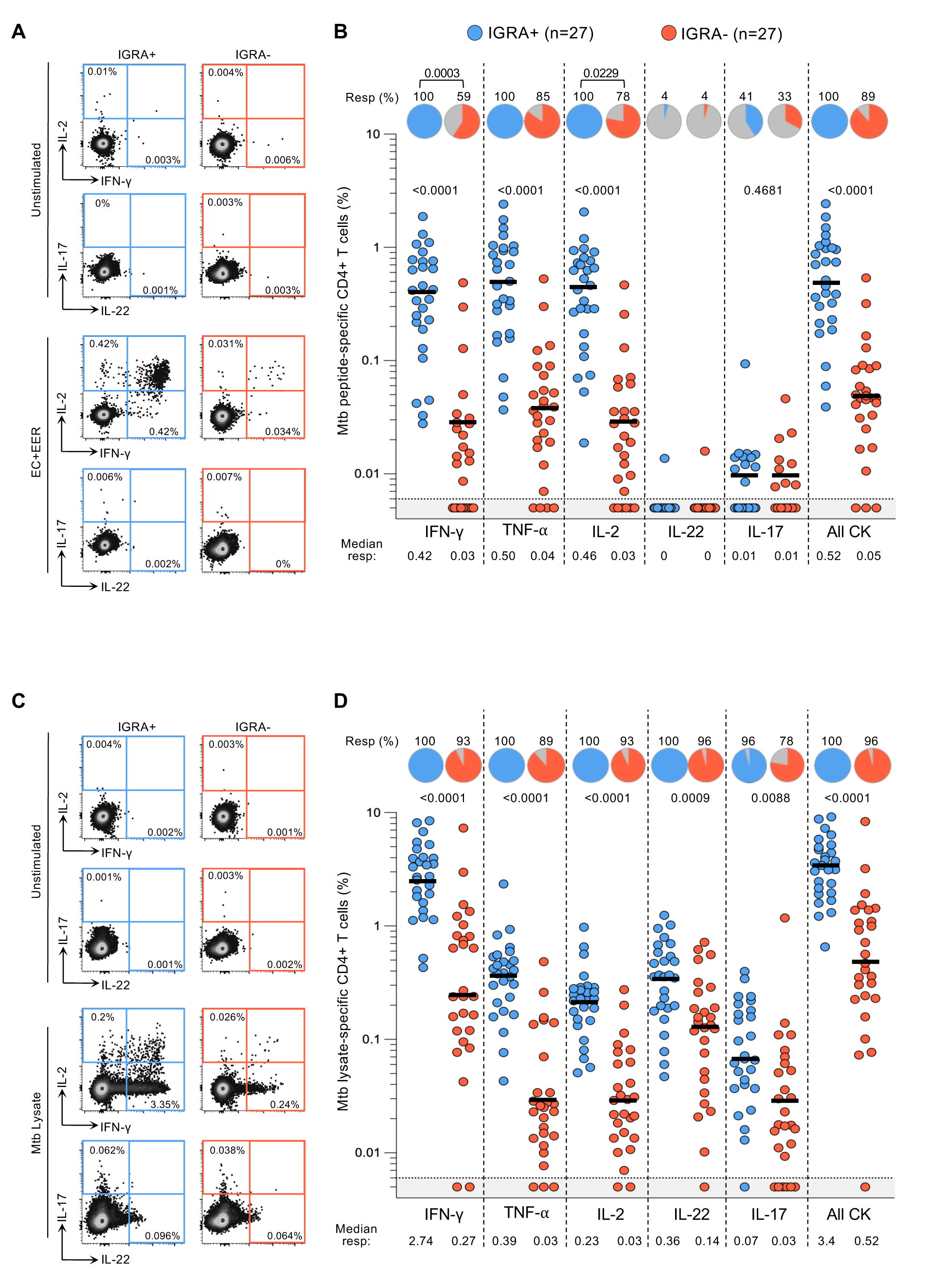
Mtb-specific CD4+ cytokine responses in IGRA+ and IGRA- participants with sustained occupational exposure. **(A** and **C)** Representative flow cytometry plots depicting IFN-γ, IL-2, IL-22 and IL-17 production from CD4^+^ T cells after stimulation with either Mtb peptide pool consisting of ESAT-6, CFP-10 (‘EC’) and EspC, EspF and Rv2348-B (’EER’) **(A)** or Mtb lysate **(C)** in whole blood of IGRA+ (blue) and IGRA- (red) participants. **(B** and **D)** Frequency of cytokine-producing CD4^+^ T cells cytokine in response to either Mtb peptide pool **(B)** or Mtb lysate **(D)** in IGRA+ and IGRA- participants. Statistical comparisons were performed using the Mann-Whitney U test. *p<0.05* was considered statistically significant. The number of participants is indicated on the graphs. Horizontal bars represent the median of responders. Pies indicate the proportion of participants in each group with an above background response to Mtb antigen stimulation. The Fisher’s exact test was used to compare proportion of responders between IGRA+ and IGRA- participants.

### Mtb-specific responses in a subset of IGRA- participants are directed exclusively at EspC, EspF and Rv2348-B

Next, we investigated whether Mtb-specific responses detected in IGRA- participants were directed at antigens outside the ESAT-6 and CFP-10 (EC) peptides, namely EspC, EspF and Rv2348-B (EER). PBMC from 14 IGRA- participants who exhibited a response to the combined Mtb peptide pool (EC+EER) in a whole blood assay (**Figure 1B**) were stimulated with the combined (EC+EER) or separate EC and EER peptide pools, and CD4+ IFN-γ+ T cell responses were measured (**Figure 2A**). Half of these participants (7/14) responded to EER, including four who showed no detectable response to EC and three who responded to both EER and EC. Only one participant (1/14, 7.1%) responded exclusively to EC, while the remaining 6 participants (6/14, 42.9%) had no detectable response to any of the tested peptide pools (**Figures 2B-D**). Of note, these latter 6 participants had a detectable response to the combined pool (EC+EER) using a whole blood assay (**Figure 1B**). This discrepancy may reflect differences in assay sensitivity between whole-blood and PBMC-based assays. In the 3 participants exhibiting a response to both EC and EER, EER-specific responses accounted for ∼33-59% of the overall response (**Figure 2D**). Overall, these findings indicate that responses to Mtb antigens not included in standard IGRA tests are detectable in a substantial proportion of IGRA- participants, with some individuals exhibiting responses exclusively to EER antigens.

**Figure 2.**
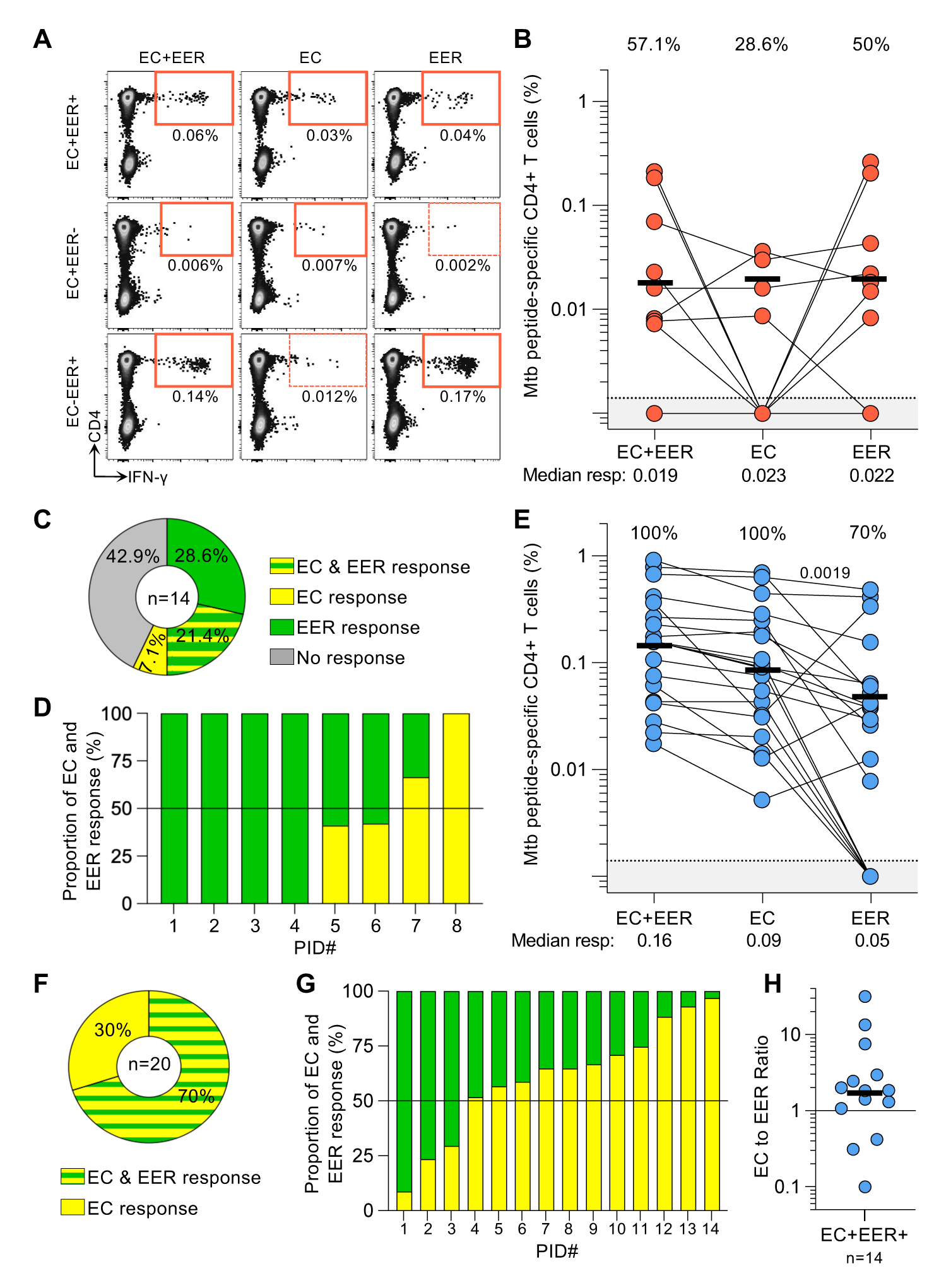
Frequency of Mtb peptide specific responses in IGRA- participants and in an independent cohort of IGRA+ participants. Representative flow cytometry plots **(A)** and frequency **(B)** of CD4^+^ IFN-γ^+^ T cell responses against full or partial Mtb peptides pools (EC+EER, EC and EER) in IGRA- participants (*n* = 14). Percentage of responders and medians for each Mtb peptide pool are indicated on the graph. **(C)** Distribution of response profiles against partial Mtb peptide pools (EC, EER). Each response profile is color-coded, with the proportion of participants indicated in each pie slice. **(D)** Percentage contribution of EC and EER responses in EC^+^EER^+^ participants (8/14 participants). **(E)** Frequency of CD4^+^ IFN-γ^+^ T cell responses against full or partial Mtb peptides pools (EC+EER, EC and EER) in community participants who tested positive on IGRA (*n* = 20). Percentage of responders and medians for each Mtb peptide pool are indicated on the graph. **(F)** Distribution of response profiles against partial Mtb peptide pools (EC, EER). Each response profile is color-coded, with the proportion of participants indicated in each pie slice. **(G)** Percentage contribution of EC and EER responses in EC^+^EER^+^ participants (14/20 participants). **(H)** Ratio of EC to EER response frequency in EC^+^EER^+^ participants. Horizontal bar represents the median. See also **Figure S1**.

To determine whether EspC, EspF and Rv2348-B are also targeted in individuals with established Mtb sensitization, we studied an independent cohort of 20 IGRA+ community participants for whom archived PBMC and HLA typing were available (**Figure S2**)^41,42^. All 20 participants had a CD4 response to the combined Mtb peptide pool and to the EC-only pool, and 70% (14/20) responded to the EER-only pool (median: 0.16% for EC+EER, 0.09% for EC and 0.05% for EER). In contrast to the IGRA- participants, no participant responded to EER alone (**Figure 2E-F**). Among the 14 participants who responded to both partial pools, EC accounted for at least half of the response in 11 participants (**Figures 2G**) and the median EC to EER response ratio was 1.8, ranging from 0.1 to 31.7 (**Figure 2H**). Overall, EER is targeted in the majority of IGRA+ participants, but always alongside EC, whereas responses restricted to EER were found exclusively in some participants from the IGRA- group.

### Mtb-specific CD4+ T cell responses map to a single immunogenic region within EspC

Having detected EER-specific CD4+ T cell responses in IGRA+ and a subset of IGRA- participants, we next sought to identify the individual epitopes targeted within the EER pool. *In silico* MHC Class II binding predictions were performed for each of the 29 peptides included in the EER pool using NetMHCIIpan 4.1 BA, considering the HLA-DR, -DQ and -DP alleles of each participant. Predictions were considered positive at a percentile rank lower or equal to 10% and a binding affinity (IC50) of 1000 nM or lower (**Figure S4**). Predicted binding was identified in three regions of EspC and one region of EspF. The peptides with the highest predicted binding affinities within these regions were selected for individual testing in six IGRA+ and two IGRA- participants **(Figure 3A and 3C**).

**Figure 3.**
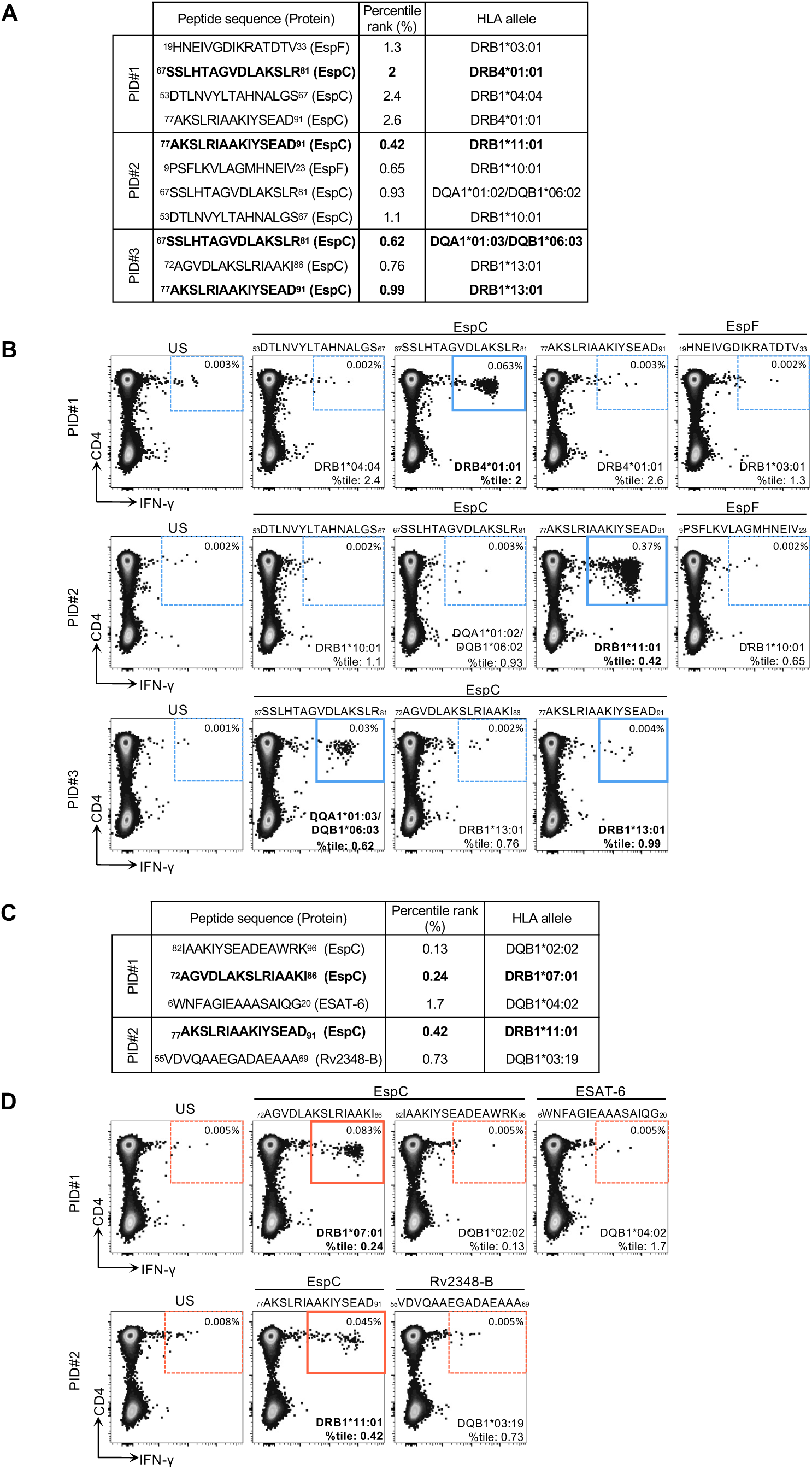
Identification of reactive single peptides of EER in IGRA- participants and an independent cohort of IGRA+ participants. **(A)** HLA-DR, -DQ and –DP alleles are shown for three selected IGRA+ participants’ alleles. Peptides with the lowest percentile rank selected for testing based on predictions using the Immune Epitope Database (IEDB) MHC class II epitope prediction tool (http://tools.iedb.org/mhcii/), using the NetMHCIIpan 4.1 BA as the prediction method. Experimentally confirmed reactive peptides and their predicted restricting alleles are indicated in bold. **(B)** Flow cytometry plots depicting confirmed CD4^+^ IFN-γ^+^ T cell responses after stimulation with individual reactive peptides. Amino acid sequence and protein of origin are indicated above each plot. **(C)** HLA-DR, -DQ and –DP alleles shown for two IGRA- participants. Peptides with the lowest percentile rank selected for testing based on predictions using the IEDB MHC class II epitope prediction tool, using the NetMHCIIpan 4.1 BA as the prediction method. Experimentally confirmed reactive peptides and their predicted restricting alleles are indicated in bold. **(D)** Flow cytometry plots depicting confirmed CD4^+^ IFN-γ^+^ T cell responses after stimulation with individual reactive peptides. Amino acid sequence and protein of origin are indicated above each plot.

Among the IGRA+ participants, the EspC peptide _67_SSLHTAGVDLAKSLR_81_ elicited a response in 4 of 6 participants, and the EspC peptide _77_AKSLRIAAKIYSEAD_91_ elicited a response in 3 of 6 participants (**Figures 3A, 3B and S5**). The peptide _67_SSLHTAGVDLAKSLR_81_ was predicted to be restricted by HLA-DRB4*01:01, HLA-DQA1*01:03/DQB1*06:02 and HLA-DQA1*01:03/DQB1*06:03, while _77_AKSLRIAAKIYSEAD_91_ was predicted to bind HLA-DRB1*11:01 and HLA-DRB1*13:01. Amongst IGRA- participants, the EspC peptides _72_AGVDLAKSLRIAAKI_86_ and _77_AKSLRIAAKIYSEAD_91_ elicited CD4 responses and were predicted to be restricted by HLA-DRB1*07:01 and HLA-DRB1*11:01, respectively (**Figure 3C and 3D**). Notably, the peptide ⁷⁷AKSLRIAAKIYSEAD⁹¹ was recognized by participants from both groups, identifying a shared immunogenic region within EspC that is targeted irrespective of IGRA status.

All three reactive peptides are overlapping 15mers within EspC residues 67-91. Neither of the flanking peptides, _53_DTLNVYLTAHNALGS_67_ and _82_IAAKIYSEADEAWRK_96_, elicited a detectable response, nor did any of the EspF, Rv2348-B or ESAT-6 peptides tested (**Figures 3B and 3D**). The pattern of reactivity within this region differed between participants. Among IGRA+ participants, PID#1 and PID#2 each responded to only one of the peptides _67_SSLHTAGVDLAKSLR_81_ and _77_AKSLRIAAKIYSEAD_91_, whereas PID#3 responded to both but not to the intervening peptide _72_AGVDLAKSLRIAAKI_86_. These data suggest that the region contains multiple overlapping epitopes that can be recognized and potentially presented by different HLA class II molecules across both cohorts.

## DISCUSSION

We show that in healthcare workers with at least five years of occupational exposure in TB hospitals, 24/27 (89%) participants who tested negative by both the TST and the IGRA had detectable Mtb-specific CD4+ T cell responses to a combined peptide pool spanning five Mtb proteins: ESAT-6 and CFP-10 (EC), and EspC, EspF and Rv2348-B (EER), measured by production of IFN-γ, TNF-α, IL-2, IL-17 or IL-22. IFN-γ, the cytokine measured by IGRA test, was produced by 16/27 (59%), and the remaining responders were identified by the other cytokines. Among the 14 participants retested with separate pools, four participants responded to EspC, EspF and Rv2348-B with no detectable response to ESAT-6 or CFP-10. The responses we were able to map, in two IGRA- participants and in six participants from an independent IGRA+ cohort, fell within a single region of EspC. These findings indicate that some individuals classified as resistant to Mtb infection are sensitized to Mtb antigens that are not included in the IGRA.

Although Mtb-specific CD4+ T cell responses were detected in most IGRA- participants, their magnitude was lower than the IGRA+ group. Among IGRA- responders, median frequencies were approximately 14-fold lower for IFN-γ and 10-fold lower for all cytokines combined. Nevertheless, the proportion of IGRA- participants with detectable IFN-γ responses was higher than reported in several previous studies of resister cohorts, which found either low frequencies or no detectable Mtb-specific IFN-γ responses^15,28,29^. This discrepancy may partly reflect differences in assay sensitivity, where intracellular cytokine staining by flow cytometry detects IFN-γ production at the single-cell level while the IGRA measures IFN-γ released into plasma. Moreover, the inclusion of three additional peptide pools spanning Mtb-specific proteins not represented in the standard IGRA may also have contributed to the higher detection rate observed. Indeed, four participants responded exclusively to EspC, EspF and Rv2348-B, indicating that their response would have been missed if stimulation had been restricted to the standard IGRA antigens, ESAT-6 and CFP-10.

Responses to EspC, EspF and Rv2348-B likely reflect Mtb exposure rather than cross-reactivity to environmental mycobacteria, since these proteins show limited homology with those of most non-tuberculous mycobacteria, and were selected as diagnostic antigens because they are not recognized in BCG-vaccinated individuals; an assay combining them with CFP-10 achieved enhanced sensitivity with no loss of specificity^34,36^. In addition, EspC is not presented by BCG, since its secretion depends on the ESAT-6 secretion system-1 (ESX-1) apparatus encoded within region of difference 1 (RD1), which is absent from all BCG strains^33^.

The identification of EspC as an immunological target is consistent with previous reports of frequent EspC recognition in both latent infection and active disease^32–34,43–45^. The reactive peptides mapped to the EspC residues 67 to 91, and the reactivity patterns suggest that this region contains multiple epitopes. In silico prediction indicated different potential HLA-DR restrictions: DRB1*13:01 and DRB1*11:01 predicted for peptide residues 77 to 91 and DRB1*07:01 for peptide residues 72 to 86. Recognition of the EspC 77 to 91 peptide in participants with different predicted restricting alleles is consistent with the promiscuous HLA binding characteristic of CD4 epitopes^46^. A region containing multiple epitopes with the potential to bind several common HLA alleles may support broader population-level recognition than an epitope restricted to a single allele. In a Cape Town cohort, DRB1*07:01, DRB1*11:01 and DRB1*13:01 occur at allele frequencies of 9%, 7% and 10% respectively, and all three are also common in populations worldwide^47,48^.

Responses in the IGRA- group were not confined to IFN-γ. TNF-α responses were detected in 85% of participants and IL-2 responses in 78%, compared to 59% for IFN-γ, and 8/27 participants had a detectable TNF-α or IL-2 response in the absence of an IFN-γ response. This is consistent with reports from resister cohorts showing IFN-γ-independent Mtb-specific CD4 T cell responses in South African gold miners^28^, clonally expanded Mtb-specific CD4 T cells with a Th17-associated phenotype in people who resist infection^29^, and household contacts in Nairobi, where antigen-specific IL-2 and TNF responses identified additional Mtb-sensitized individuals beyond those identified by the IFN-γ response^49^. IL-17 responses were detected in 33% of our IGRA- and 41% of our IGRA+ group, while IL-22 responses were almost absent in response to peptides in both groups, but were readily detected in response to lysate, as we have reported previously^39,40^. Our data cannot establish whether these responses contribute to protection or are markers of previous exposure.

These findings also have implications for how the TB resister phenotype is defined. In our cohort, a negative IGRA and TST result did not exclude sensitization to Mtb antigens, suggesting that broader antigen panels may be needed to distinguish individuals who have truly resisted infection from those who have developed immune responses to Mtb antigens not included in current tests. Indeed, expanded IGRA formats incorporating additional Mtb antigens have demonstrated improved sensitivity compared with the standard ESAT-6 and CFP-10 format^34–36,50,51^.

Notably, six of the 14 IGRA- participants who responded to the combined EC plus ERR peptide pool in the whole blood assay showed no detectable response to any peptide pools when retested using PBMC. We therefore could not determine which antigens they recognized. Given that their whole-blood responses were of low magnitude, differences in assay sensitivity may explain why these responses were not detected in PBMC. Three other IGRA- participants showed no detectable cytokine responses in the whole blood assay. This could reflect recognition of antigens absent from our pool, or a lack of sensitization to Mtb, in which case they may represent individuals who have genuinely resisted Mtb infection. A broader antigen panel may help distinguish between these possibilities and improve the characterization of the TB resister phenotype.

In summary, most healthcare workers who tested negative by both the TST and the IGRA exhibited detectable Mtb-specific CD4+ T cell responses when multiple cytokines were assessed, although only 59% had detectable IFN-γ responses. Responses to EspC, EspF, and Rv2348-B, which are not included in the standard IGRA, were detected in a subset of these participants. EspC-specific responses mapped to a single region containing multiple potential epitopes. These findings suggest that the current definition of resistance to Mtb infection may include individuals with evidence of Mtb sensitization that is not captured by standard diagnostic tests.

### Limitations of the study

TB exposure was inferred from duration of employment in a TB hospital, which is a relatively coarse measure for cumulative exposure and infectious dose. In addition, the availability of cryopreserved cells limited individual peptide testing to two participants in the IGRA- group and six in the IGRA+ group, so only limited comparisons could be made between the groups. Only a subset of IGRA- participants were HLA typed, and we relied on *in silico* binding predictions rather than confirming HLA restriction experimentally. Access to an HLA-typed cohort with archived PBMC provided an opportunity to explore peptide-specific responses in a second cohort. However, the cohort differed from the healthcare workers in both HIV status and recruitment setting, and comparisons between the cohorts are therefore descriptive. Finally, participants were classified according to IGRA status at a single time point. Given that IGRA conversion and reversion can occur in exposed populations^52^, a single negative result cannot establish persistent IGRA negativity, and longitudinal testing would be required to confirm persistent negativity^53^.

## RESOURCE AVAILABILITY

### Lead contact

Further information and requests for resources and reagents should be directed to and will be fulfilled by the lead contact: Wendy A. Burgers.

### Material Availability

Materials will be made available by request to Wendy A. Burgers.

### Data and Code Availability

The published article includes all data generated or analysed during this study, and summarized in the accompanying tables, figures, and supplemental materials.

## ACKNOWLEDGEMENTS

We thank all study participants for their participation and time. We thank the members of the Burgers lab/Cellular Immunology Platform for keeping the lab running. This work was supported by the EDCTP2 programme of the European Union (EU)’s Horizon 2020 programme (Training and Mobility Action TMA2016SF-1535-CaTCH-22 to W.B.). C.R. was supported by the EDCTP2 program of the European Union’s Horizon 2020 programme (TMA2017SF-1951-TB-SPEC), the Wellcome Trust (226137/Z/22/Z) and the National Institutes of Health (NIH) (R21AI148027). M.S.S. was supported by the Wellcome Trust (211360/Z/18/Z) and the National Research Foundation of South Africa (UID127558). R.A. was supported by the National Research Foundation of South Africa (UID141842), Harry Crossley Foundation and Benfara Scholarship. R.B. was supported by the Carnegie Corporation of New York DEAL Fellowship, the Fondation Botnar under the EDCTP2 program (TMA2020CDF-3187 to R.B.) supported by the European Union, and the United Kingdom Medical Research Council African Research Leaders Fellowship (UKRI949). We would like to thank BEI Resources, NIAID, NIH for the following reagent: *Mycobacterium tuberculosis*, strain H37Rv, whole cell lysate, NR-14822.

## AUTHOR CONTRIBUTIONS

Established the healthcare worker cohort: M.S.S.; recruited and managed participants, M.S.S.; conceived the study and designed the experiments, M.S.S., W.A.B., C.R., R.B.; provided mentorship and clinical guidance during study conception and recruitment of participants, G.M. and C.S.; performed blood collection and DNA extraction, A.Ba., N.M. and A.Be.; performed T cell assays, R.A.; performed NGS and HLA typing, Z.V.; data analysis and QC, W.A.B., C.R., R.B. and R.A.; writing - original draft, W.A.B., C.R., R.B. and R.A.; reviewed and edited the manuscript: R.A., R.B., N.M., A.B., Z.V., M.S.S., C.R. & W.A.B.

## DECLARATION OF GENERATIVE AI AND AI-ASSISTED TECHNOLOGIES

During the preparation of this work, the author(s) used DeepL Write (https://www.deepl.com/en/write) in order to improve language and readability. After using this tool or service, the author(s) reviewed and edited the content as needed and take(s) full responsibility for the content of the publication.

## STAR★METHODS

### KEY RESOURCES TABLE

| REAGENT OR RESOURCE | SOURCE | IDENTIFIER |
|---|---|---|
| Antibodies |  |  |
| Purified NA/LE anti-human CD28 (clone 28.2) | BD Pharmingen | Cat# 555725; RRID:AB_2130052 |
| Purified NA/LE anti-human CD49d (clone L25) | BD Pharmingen | Cat# 555501; RRID:AB_396068 |
| CD14 APC-Cy7 (clone HCD14) | Biolegend | Cat# 325620; RRID:AB_830693 |
| CD19 APC-Cy7 (clone HIB19) | Biolegend | Cat# 302218; RRID:AB_314247 |
| CD4-PE-Cy7 (clone SK3) | Biolegend | Cat# 344612; RRID:AB_2028479 |
| CD8-BV510 (clone RPA-8) | Biolegend | Cat# 301048; RRID:AB_2561942 |
| CD45RA-BV570 (clone HI100) | Biolegend | Cat# 304132; RRID:AB_2563813 |
| CD27-PE-Cy5 (clone 1A4CD27) | Beckman Coulter | Cat# 6607107; RRID:AB_10641617 |
| HLA-DR-BV605 (clone L243) | Biolegend | Cat# 307640; RRID:AB_2561913 |
| CD3-BV650 (clone OKT3) | Biolegend | Cat# 317324; RRID:AB_2563352 |
| IFN-g Alexa 700 (clone B27) | BD Biosciences | Cat# 557995; RRID:AB_396977 |
| TNF-BV785 (clone MAb11) | Biolegend | Cat# 502948; RRID:AB_2565858 |
| IL-17-FITC (clone BL168) | Biolegend | Cat# 512304; RRID:AB_961390 |
| IL-22-PE (clone 22URTI) | Thermofisher Scientific | Cat# 12-7229-42; RRID:AB_1834463 |
| IL-2 PE/Dazzle 594 (clone MQ1-17H12) | Biolegend | Cat# 500344; RRID:AB_2564091 |
| Bacterial and virus strains |  |  |
| *Mycobacterium tuberculosis* Whole Cell Lysate (strain H37Rv) (NR-14822) | BEI Resources | https://www.beiresources.org |
| Biological samples |  |  |
| Healthcare worker blood samples | Brooklyn Chest Hospital, DP Marais Hospital and Site B Ubuntu Clinic in Khayelitsha, Cape Town, South Africa. | https://www.westerncape.gov.za/health-wellness/facility/brooklyn-chest-hospital<br>https://www.westerncape.gov.za/health-wellness/facility/dp-marais-tb-hospital<br>https://www.westerncape.gov.za/health-wellness/facility/khayelitsha-site-b-chc |
| Independent IGRA+ cohort blood samples | Site B Ubuntu Clinic, Khayelitsha in Cape Town, South Africa | https://www.westerncape.gov.za/health-wellness/facility/khayelitsha-site-b-chc |
| Chemicals, peptides, and recombinant proteins |  |  |
| Brefeldin A | Sigma-Aldrich | Cat# B7651-5MG |
| RPMI Medium 1640 | Thermofisher Scientific | Cat# 21875091 |
| 1XPBS | Thermofisher Scientific | Cat# 10010056 |
| Dimethyl sulfoxide (DMSO) | Sigma-Aldrich | Cat# D5879 |
| Cytiva Hyclone - Research Grade Fetal Bovine Serum (FBS) - South American Origin, Irradiated | Separations | Cat#SV30160.03IR30-45 |
| Critical commercial assays |  |  |
| BD FACS Lysing Solution | BD Biosciences | Cat # 349202 |
| BD Perm/Wash Buffer | BD Biosciences | Cat# 554723 |
| BD Cytofix/Cyto perm buffer | BD Biosciences | Cat# 554722 |
| LIVE/DEAD Fixable Near-IR Dead Cell Stain Kit | Invitrogen | Cat# L34975 |
| Software and algorithms |  |  |
| FACS Diva 9 | BD Biosciences | https://www.bdbiosciences.com/ |
| FlowJo 10 | FlowJo, LLC | https://www.flowjo.com/ |
| Graphpad Prism 10 | Graphpad | https://www.graphpad.com/ |

### EXPERIMENTAL MODEL AND SUBJECT DETAILS

#### Study Participants

Recruited participants were healthcare workers in regular contact with TB patients in TB hospitals in Cape Town, South Africa (n=54). All participants were at least 18 years of age, HIV-uninfected and working in a TB treatment facility for 5 years or more. Participants with signs of active TB/ a prior TB diagnosis or any chronic disease were excluded. The tuberculin skin test (TST) and IFN-γ release assay (IGRA) (QuantiFERON-TB Gold Plus, QIAGEN, Hilden, Germany) were used to screen for Mtb infection. Samples were collected between May 2022 and October 2022. A negative IGRA test was defined as a value below 0.35 IU/mL, as stipulated by the manufacturer. Participants were classified into two groups: IGRA- (if TST- and IGRA-) or IGRA+ (if TST+ and IGRA+). All participants were HIV negative and had no history of asthma or any chronic obstructive pulmonary diseases. .Written informed consent was obtained from all participants and the study was approved by the University of Cape Town Human Research Ethics Committee (031/2019). An independent IGRA+ cohort consisting of community participants was recruited from Khayelitsha, Cape Town, South Africa (n=20)^41,42^. Participants had a median age of 28 years, all were Mtb-sensitized (based on positive IGRA) and 35% (7/20) were HIV-infected, with a median blood CD4+ T cell count of 807 cell/mm^3^. Written informed consent was obtained from all participants and the study was approved by the University of Cape Town Human Research Ethics Committee (158/2010 and 896/2014)

### METHODS DETAILS

#### Mycobacterium tuberculosis Antigens and Peptides

The following antigens were used in whole blood and PBMC-based T cell assays: Mtb whole cell lysate (strain H37Rv, BEI Resources, NR-14822), an Mtb-specific peptide pool (ECEER) consisting of sixty four 15mer peptides spanning the immunogenic regions of five Mtb-specific proteins: the Early Secretory Antigenic Target 6 (ESAT-6, 17 peptides), Culture Filtrate Protein 10 (CFP-10, 18 peptides), ESX-1 secretion-associated protein C (EspC, 14 peptides), ESX-1 secretion-associated protein F (EspF, 6 peptides) and Rv2348-B (9 peptides), synthesised (Peptides & Elephants GmbH, Hennigsdorf, Germany). Peptide sequences are listed in **Figure S2.** Phytohemagglutinin (PHA) (Thermofisher Scientific, Waltham, USA) was used as a positive control.

#### Whole blood-based and PBMC T cell assay

Whole blood was collected in sodium heparin tubes and processed within 4 hours of collection. The whole blood stimulation protocol was adapted from an intracellular cytokine staining detection assay optimized for detection of Mtb-specific T cell responses^54,55^. Briefly, 500 μl of blood was stimulated with Mtb whole cell lysate (10 μg/ml), Mtb-specific peptides (EC+EER) (2 μg/ml) or PHA (10 μg/ml) for 24 hours at 37°C in the presence of co-stimulatory antibodies against CD28 (clone 28.2) and CD49d (clone L25) (1 μg/ml each; BD Biosciences, San Jose, USA) and Brefeldin A (10 μg/ml, Sigma-Aldrich, St Louis, USA). Unstimulated cells were incubated with co-stimulatory antibodies only. After 19 hours, Brefeldin A (10 μg/ml, Sigma-Aldrich, St Louis, USA) was added to unstimulated and Mtb cell lysate stimulated cells. After 5 hours, blood was treated with EDTA (2 mM) for 15 minutes followed by red blood cell lysis and white cell fixation using FACS lysing solution (BD Biosciences, San Jose, USA) for 10 minutes. Cells were then cryopreserved in freezing media: 90% heat-inactivated fetal bovine serum (FBS, Thermofisher Scientific, Waltham, USA) and 10% dimethyl sulfoxide (DMSO) and stored at -80°C until batch staining. For PBMC, cryopreserved cells were thawed, washed and rested for 4 hours in RPMI (Sigma-Aldrich, St Louis, USA) supplemented with 10% FBS. After resting, cells were seeded in a 96-well plate and stimulated with a full Mtb-specific peptide pool (EC+EER) and partial Mtb peptide pools (EC or EER alone) (2 μg/ml for each pool) for 16 hours at 37°C in the presence of Brefeldin A (10 μg/ml) and co-stimulatory antibodies as before.

#### Cell Staining and Flow Cytometry

Cryopreserved fixed cells were thawed and washed with FACS washing buffer consisting of 1% FBS in 1X phosphate buffered saline (PBS). Freshly stimulated PBMC were washed with PBS and stained with LIVE/DEAD Fixable Near-IR Stain (Invitrogen, Carlsbad, USA). Cells were incubated at room temperature in the dark for 30 minutes with the following surface antibodies: CD4-PE-Cy7 (SK3), CD14-APC-Cy7 (HCD14,), CD19-APC-Cy7 (HIB19) and CD8-BV510 (RPA-T8) (all BioLegend, San Diego, USA). Cryopreserved fixed cells were permeabilized with Perm/Wash buffer (BD Biosciences, San Jose, USA) and PBMCs were permeabilized and fixed with Cytofix/cytoperm (BD Biosciences, San Jose, USA), followed by intracellular staining with CD3-BV650 (OKT3, BioLegend, San Diego, USA), IL-17-FITC (BL168), TNF-α BV786 (MAb11), IL-2-APC (MQ1-17H12)(all BioLegend, San Diego, USA), IFN-γ-AlexaFluor 700 (B27, BD Biosciences, San Jose, USA) and IL-22-PE (22URTI, Thermofisher Scientific, Waltham, USA). Lastly, cells were washed and fixed with 1% paraformaldehyde (Thermofisher Scientific, Waltham, USA). Stained cells were acquired on a FACSymphony (BD Biosciences, San Jose, USA) and analysed using FlowJo (v10, Tree Star LLC, Ashland,, USA). Cells were gated on time, singlets, CD14^-^ CD19^-^, CD3+ T cells. Results are expressed as a frequency of CD4+ T cells expressing IFN-γ, IL-2, TNF-α, IL-17 and IL-22. A positive cytokine responses was defined as at least twice the background (cytokine response from unstimulated cells) and 5 cytokine events.

#### HLA typing

Genomic DNA was extracted from PBMC using standard techniques (QIAamp DNA Blood Mini Kit, QIAGEN, Hilden, Germany). HLA locus enrichment of class II (DRB1, DQB1, and DPB1) HLA loci was performed using the NGSgo®-MX6-1 multiplex PCR (GenDX, Utrecht, Netherlands), following the manufacturer’s instructions. Subsequently, sequencing libraries were prepared with the NGSgo-LibrX kit, indexed using the NGSgo-IndX I, II, and III plates (both from GenDX, Utrecht, Netherlands), and then pooled as per the manufacturer’s instructions. Pooled libraries were loaded onto a MiSeq V2 flow cell (Illumina, San Diego, USA) at a concentration of 12 pM and sequenced using a 300-cycle MiSeq reagent kit V2 (Illumina, San Deigo, USA). Paired-end sequencing was conducted on the MiSeq NGS platform (Illumina, San Diego, USA) with 151 cycles in each direction. Four-digit level HLA typing calls were determined using the NGS-engine HLA typing software package, Version 3.1.0 (GenDX, Utrecht, Netherlands), in conjunction with version 3.55.0 of the IPD-IMGT/HLA database.

#### *In silico* epitope-HLA binding prediction

Class II binding predictions for CD4+ T cell epitopes were performed using the Immune Epitope Database (IEDB, http://tools.iedb.org/main/tcell/). All peptides included in the EC+EER peptide pools **(Figure S2**) were submitted to IEDB MHC class II epitope prediction tool (http://tools.iedb.org/mhcii/) using NetMHCIIpan 4.1 BA as a prediction method, including all HLA-DP, DQ and DR alleles identified in the IGRA- healthcare worker cohort or IGRA+ community cohort. Selected predicted epitopes with a percentile rank *≤* 10 and IC50 *≤* 1000nM were chosen for individual peptide testing.

### QUANTIFICATION AND STATISTICAL ANALYSIS

All statistical analyses were performed using Prism (v10.1.1; GraphPad Software Inc, San Diego, USA). All comparisons were made using non-parametric tests. The Mann-Whitney and Wilcoxon signed rank tests were used for unmatched and paired samples, respectively. The Fisher’s exact test was used to compare proportion of responders (represented as pie charts). *p* < 0.05 was considered significant.

