## Supplementary material for "EspC-specific CD4 T cell responses in healthcare workers with sustained occupational exposure to *Mycobacterium tuberculosis*": Supp Figures 1-5

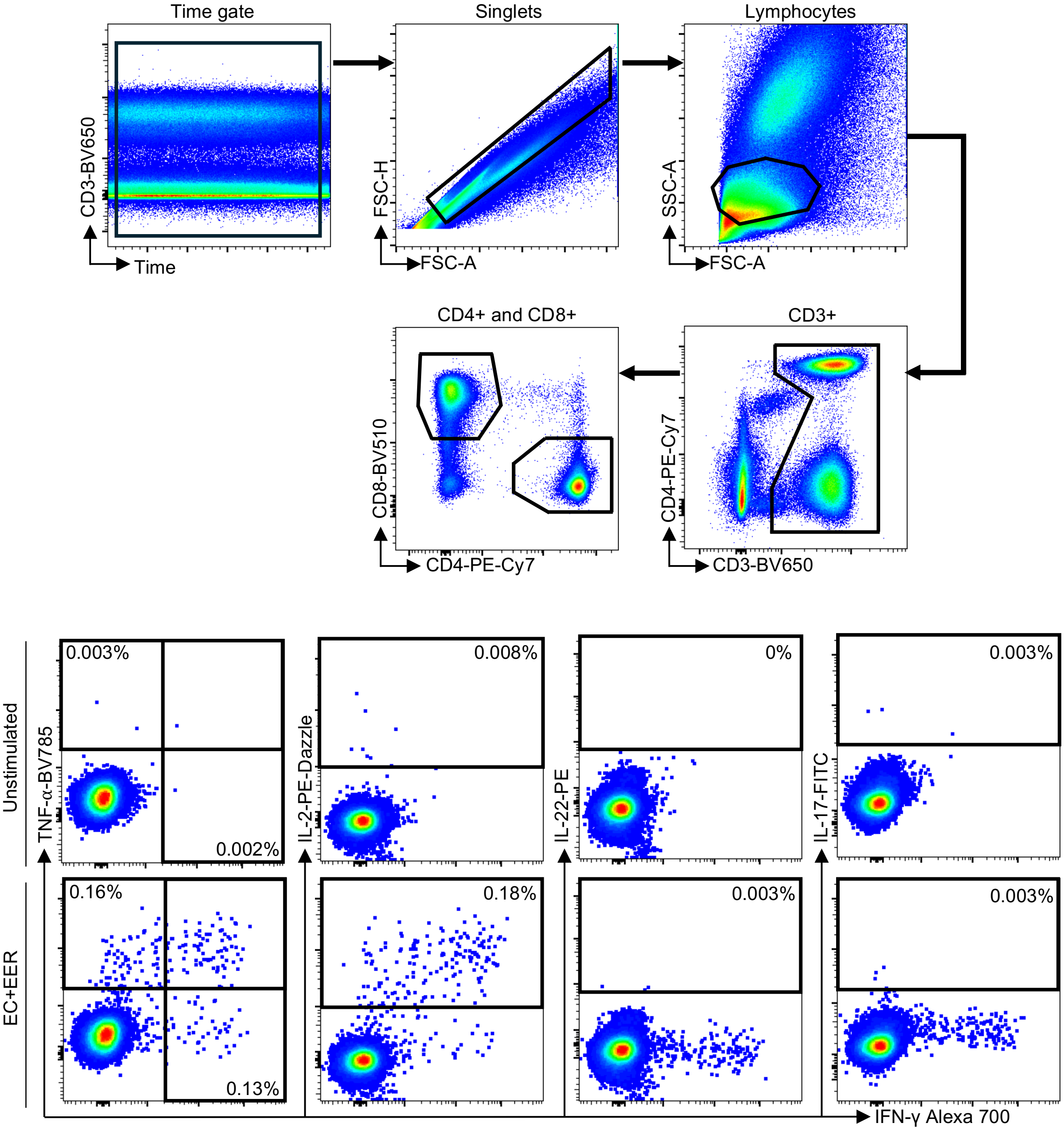


**Supplementary Figure S1. Gating strategy, relating to Figure 1, for identification of Mtb-specific CD4+ T cell responses.** Representative flow cytometry dot plots depicting the gating strategy used for identification of cytokine producing CD4+ T cells upon stimulation with the Mtb peptide pool containing ESAT-6 and CFP-10 (‘EC’) and EspC, EspF and Rv2348-B (‘EER’). Events were gated on Time, Singlets (Forward Scatter (FSC)-H v FSC-A), Lymphocytes (FSC-A v Side Scatter (SSC)-A), CD3+ lymphocytes finally on CD4+ T cells. Cytokine positive events were subsequently identified by gating on IFN-γ, TNF-α and IL-2 expressing cells following Mtb peptide stimulation. **)**

| | IGRA+/LTBI |
|---|---|
| Sample Size (n) | 20 |
| Age (years)* | 28 (21-34) |
| Gender [n (% Female)] | 12 (60%) |
| IGRA (IU/ml)* | 5.1 (2.2-10.2) |
| HIV infected [n (%)] | 7 (35%) |
| $CD4^+$ T-cell count* (cells/$mm^3$) | 807 (601-904) |

*IQR and Median, IGRA: IFN-γ Release Assay

**Supplementary Figure S2 Clinical characteristics of independent IGRA+ cohort of community members.**

**A**

| Peptide Number | aa | | Peptide sequence |
|---|---|---|---|
| 1 | 29-43 | EspC | GVEAAAGLGESVAIT |
| 2 | 34-47 | | AGLGESVAITHGPY |
| 3 | 38-52 | | ESVAITHGPYCSQFN |
| 4 | 43-57 | | THGPYCSQFNDTLNV |
| 5 | 48-62 | | CSQFNDTLNVYLTAH |
| 6 | 53-67 | | DTLNVYLTAHNALGS |
| 7 | 58-72 | | YLTAHNALGSSLHTA |
| 8 | 62-76 | | HNALGSSLHTAGVDL |
| 9 | 67-81 | | SSLHTAGVDLAKSLR |
| 10 | 72-86 | | AGVDLAKSLRIAAKI |
| 11 | 77-91 | | AKSLRIAAKIYSEAD |
| 12 | 82-96 | | IAAKIYSEADEAWRK |
| 13 | 87-101 | | YSEADEAWRKAIDGL |
| 14 | 92-103 | | EAWRKAIDGLFT |
| 15 | 9-23 | EspF | PSFLKVLAGMHNEIV |
| 16 | 14-28 | | VLAGMHNEIVGDIKR |
| 17 | 19-33 | | HNEIVGDIKRATDTV |
| 18 | 24-37 | | GDIKRATDTVAGIS |
| 19 | 28-42 | | RATDTVAGISGRVQL |
| 20 | 33-44 | | VAGISGRVQLTH |
| 21 | 55-69 | Rv2348-B | VDVQAAEGADAEAAA |
| 22 | 60-74 | | AEGADAEAAAMDEWD |
| 23 | 65-79 | | AEAAAMDEWDEWQAW |
| 24 | 70-84 | | MDEWDEWQAWNEWVA |
| 25 | 75-88 | | EWQAWNEWVAENAE |
| 26 | 79-93 | | WNEWVAENAEPRFEV |
| 27 | 84-98 | | AENAEPRFEVPRSSS |
| 28 | 89-103 | | PRFEVPRSSSSVIPH |
| 29 | 94-108 | | PRSSSSVIPHSPAAG |

**B**

| Peptide Number | aa | | Peptide sequence |
|---|---|---|---|
| 30 | 1-15 | CFP-10 | MAEMKTDAATLAQEA |
| 31 | 6-20 | | TDAATLAQEAGNFER |
| 32 | 11-25 | | LAQEAGNFERISGDL |
| 33 | 16-30 | | GNFERISGDLKTQID |
| 34 | 21-35 | | ISGDLKTQIDQVEST |
| 35 | 26-40 | | KTQIDQVESTAGSLQ |
| 36 | 31-45 | | QVESTAGSLQGQWRG |
| 37 | 36-50 | | AGSLQGQWRGAAGTA |
| 38 | 41-55 | | GQWRGAAGTAAQAAV |
| 39 | 46-60 | | AAGTAAQAAVVRFQE |
| 40 | 51-65 | | AQAAVVRFQEAANKQ |
| 41 | 56-70 | | VRFQEAANKQKQELD |
| 42 | 61-75 | | AANKQKQELDEISTN |
| 43 | 66-80 | | KQELDEISTNIRQAG |
| 44 | 71-85 | | EISTNIRQAGVQYSR |
| 45 | 76-90 | | IRQAGVQYSRADEEQ |
| 46 | 81-95 | | VQYSRADEEQQQALS |
| 47 | 86-100 | | ADEEQQQALSSQMGF |
| 48 | 1-15 | ESAT-6 | MTEQQWNFAGIEAAA |
| 49 | 6-20 | | WNFAGIEAAASAIQG |
| 50 | 11-25 | | IEAAASAIQGNVTSI |
| 51 | 16-30 | | SAIQGNVTSIHSLLD |
| 52 | 21-35 | | NVTSIHSLLDEGKQS |
| 53 | 26-40 | | HSLLDEGKQSLTKLA |
| 54 | 31-45 | | EGKQSLTKLAAAWGG |
| 55 | 36-50 | | LTKLAAAWGGSGSEA |
| 56 | 41-55 | | AAWGGSGSEAYQGVQ |
| 57 | 46-60 | | SGSEAYQGVQQKWDA |
| 58 | 51-65 | | YQGVQQKWDATATEL |
| 59 | 56-70 | | QKWDATATELNNALQ |
| 60 | 61-75 | | TATELNNALQNLART |
| 61 | 66-80 | | NNALQNLARTISEAG |
| 62 | 71-85 | | NLARTISEAGQAMAS |
| 63 | 76-90 | | ISEAGQAMASTEGNV |
| 64 | 81-95 | | QAMASTEGNVTGMFA |

**Supplementary Figure S3. List and sequences of 15-mer peptides in EspC, EspF and Rv-2348-B (‘EER’) (A) and ESAT-6, CFP-10 (‘EC’) (B) peptide pools.**

| | HLA-Class II Alleles | EspC | | | | | | | | | | | | | |
|---|---|---|---|---|---|---|---|---|---|---|---|---|---|---|---|
| | | 1 | | 2 | | 3 | | 4 | | 5 | | 6 | | 7 | |
| | | % Rank | IC50 | % Rank | IC50 | % Rank | IC50 | % Rank | IC50 | % Rank | IC50 | % Rank | IC50 | % Rank | IC50 |
| LTBI/IGRA+ | DRB1*01:02 | | | | | | | | | | | | | | |
| | DRB1*03:01 | | | | | | | | | | | | | | |
| | DRB1*04:01 | | | | | | | | | | | 0.19 | 19.73 | | |
| | DRB1*04:04 | | | | | | | | | | | 2.40 | 51.66 | | |
| | DRB1*04:05 | | | | | | | | | | | 0.72 | 44.28 | | |
| | DRB1*07:01 | | | | | | | | | 6.60 | 74.46 | 6.60 | 74.42 | | |
| | DRB1*08:04 | | | | | | | | | | | | | | |
| | DRB1*09:01 | | | | | | | | | | | 4.00 | 67.36 | | |
| | DRB1*10:01 | | | | | | | | | | | 1.10 | 14.64 | | |
| | DRB1*11:01 | | | | | | | | | | | 7.20 | 116.16 | | |
| | DRB1*11:02 | | | | | | | | | | | | | | |
| | DRB1*13:01 | | | | | | | | | | | | | | |
| | DRB1*13:02 | | | | | | | | | | | 7.00 | 100.75 | | |
| | DRB1*13:03 | | | | | | | | | | | | | | |
| | DRB1*14:01 | | | | | | | | | | | 2.80 | 104.64 | | |
| | DRB1*15:03 | | | | | | | | | | | 8.60 | 138.33 | | |
| | DRB3*01:01 | | | | | | | | | | | | | | |
| | DRB3*02:02 | | | | | | | | | | | 7.30 | 439.79 | | |
| | DRB3*03:01 | | | | | | | | | | | | | | |
| | DRB4*01:01 | | | | | | | | | | | | | | |
| | DRB5*01:01 | | | | | | | | | | | | | | |
| | DQA1*01:02/DQB1*03:19 | 8.60 | 439.66 | | | | | | | | | | | 5.20 | 353.08 |
| | DQA1*01:02/DQB1*04:02 | | | | | | | | | | | 4.60 | 517.62 | 5.50 | 549.85 |
| | DQA1*01:02/DQB1*05:01 | | | | | | | | | | | | | | |
| | DQA1*01:02/DQB1*06:02 | | | | | | | | | | | 4.80 | 174.78 | 5.10 | 181.79 |
| | DQA1*01:02/DQB1*06:09 | | | | | | | | | | | | | | |
| | DQA1*01:03/DQB1*05:01 | | | | | | | | | | | | | | |
| | DQA1*01:03/DQB1*06:02 | | | | | | | | | | | 5.30 | 514.26 | 6.50 | 593.49 |
| | DQA1*01:03/DQB1*06:03 | | | | | | | | | | | 6.10 | 836.52 | | |
| | DQA1*02:01/DQB1*02:02 | | | | | | | | | | | | | | |
| | DQA1*02:01/DQB1*04:02 | | | | | | | | | | | 4.10 | 221.09 | 5.50 | 264.79 |
| IGRA- | HLA-DRB1*07:01 | | | | | | | | | | | | | | |
| | HLA-DRB1*11:01 | | | | | | | | | | | | | | |
| | HLA-DRB1*13:01 | | | | | | | | | | | | | | |
| | HLA-DQA1*05:09/DQB1*02:02 | | | | | | | | | | | | | | |
| | HLA-DQA1*05:10/DQB1*02:02 | | | | | | | | | | | | | | |
| | HLA-DQA1*05:06/DQB1*02:02 | | | | | | | | | | | | | | |
| | HLA-DQA1*05:11/DQB1*02:02 | | | | | | | | | | | | | | |
| | HLA-DQA1*05:04/DQB1*02:02 | | | | | | | | | | | | | | |
| | HLA-DQA1*05:07/DQB1*02:02 | | | | | | | | | | | | | | |
| | HLA-DQA1*05:05/DQB1*02:02 | | | | | | | | | | | | | | |
| | HLA-DQA1*05:08/DQB1*02:02 | | | | | | | | | | | | | | |
| | HLA-DQA1*05:03/DQB1*02:02 | | | | | | | | | | | | | | |
| | HLA-DQA1*05:01/DQB1*02:02 | | | | | | | | | | | | | | |
| | HLA-DQA1*02:01/DQB1*02:02 | | | | | | | | | | | | | | |
| | HLA-DQA1*04:04/DQB1*02:02 | | | | | | | | | | | | | | |
| | HLA-DQA1*04:02/DQB1*02:02 | | | | | | | | | | | | | | |
| | HLA-DQA1*04:01/DQB1*02:02 | | | | | | | | | | | | | | |
| | HLA-DQA1*06:01/DQB1*02:02 | | | | | | | | | | | | | | |
| | HLA-DQA1*06:02/DQB1*02:02 | | | | | | | | | | | | | | |
| | HLA-DQA1*03:01/DQB1*02:02 | | | | | | | | | | | | | | |
| | HLA-DQA1*03:03/DQB1*02:02 | | | | | | | | | | | | | | |
| | HLA-DQA1*03:02/DQB1*02:02 | | | | | | | | | | | | | | |
| | HLA-DQA1*03:01/DQB1*03:19 | | | | | | | | | | | | | | |
| | HLA-DQA1*03:02/DQB1*03:19 | | | | | | | | | | | | | | |
| | HLA-DQA1*03:03/DQB1*03:19 | | | | | | | | | | | | | | |
| | HLA-DQA1*01:05/DQB1*03:19 | | | | | | | | | | | | | | |
| | HLA-DQA1*01:01/DQB1*03:19 | | | | | | | | | | | | | | |
| | HLA-DQA1*01:04/DQB1*03:19 | | | | | | | | | | | | | | |
| | HLA-DQA1*01:07/DQB1*03:19 | | | | | | | | | | | | | | |
| | HLA-DQA1*04:01/DQB1*03:19 | | | | | | | | | | | | | | |
| | HLA-DQA1*04:02/DQB1*03:19 | | | | | | | | | | | | | | |
| | HLA-DQA1*04:04/DQB1*03:19 | | | | | | | | | | | | | | |
| | HLA-DQA1*05:04/DQB1*03:19 | | | | | | | | | | | | | | |
| | HLA-DQA1*05:11/DQB1*03:19 | | | | | | | | | | | | | | |
| | HLA-DQA1*05:05/DQB1*03:19 | | | | | | | | | | | | | | |
| | HLA-DQA1*05:06/DQB1*03:19 | | | | | | | | | | | | | | |
| | HLA-DQA1*05:09/DQB1*03:19 | | | | | | | | | | | | | | |
| | HLA-DQA1*05:08/DQB1*03:19 | | | | | | | | | | | | | | |
| | HLA-DQA1*05:10/DQB1*03:19 | | | | | | | | | | | | | | |
| | HLA-DQA1*05:07/DQB1*03:19 | | | | | | | | | | | | | | |
| | HLA-DQA1*05:01/DQB1*03:19 | | | | | | | | | | | | | | |
| | HLA-DQA1*05:03/DQB1*03:19 | | | | | | | | | | | | | | |
| | HLA-DQA1*01:06/DQB1*03:19 | | | | | | | | | | | | | | |
| | HLA-DQA1*01:08/DQB1*03:19 | | | | | | | | | | | | | | |
| | HLA-DQA1*01:02/DQB1*03:19 | | | | | | | | | | | | | | |
| | HLA-DQA1*01:09/DQB1*03:19 | | | | | | | | | | | | | | |
| | HLA-DQA1*02:01/DQB1*03:19 | | | | | | | | | | | | | | |
| | HLA-DQA1*01:09/DQB1*06:03 | | | | | | | | | | | | | | |
| | HLA-DQA1*01:08/DQB1*06:03 | | | | | | | | | | | | | | |
| | HLA-DQA1*01:06/DQB1*06:03 | | | | | | | | | | | | | | |
| | HLA-DQA1*01:02/DQB1*06:03 | | | | | | | | | | | | | | |
| | HLA-DQA1*01:03/DQB1*06:03 | | | | | | | | | | | | | | |
| | HLA-DQA1*04:04/DQB1*06:03 | | | | | | | | | | | | | | |
| | HLA-DQA1*04:02/DQB1*06:03 | | | | | | | | | | | | | | |
| | HLA-DQA1*04:01/DQB1*06:03 | | | | | | | | | | | | | | |

| | HLA-Class II Alleles | EspC | | | | | | | | | | | | | |
|---|---|---|---|---|---|---|---|---|---|---|---|---|---|---|---|
| | | 8 | | 9 | | 10 | | 11 | | 12 | | 13 | | 14 | |
| | | % Rank | IC50 | % Rank | IC50 | % Rank | IC50 | % Rank | IC50 | % Rank | IC50 | % Rank | IC50 | % Rank | IC50 |
| LTBI/IGRA+ | DRB1*01:02 | | | | | 0.48 | 17.87 | | | | | | | | |
| | DRB1*03:01 | | | | | 5.90 | 266.41 | 9.10 | 435.60 | | | | | | |
| | DRB1*04:01 | | | | | 9.00 | 193.15 | | | | | | | | |
| | DRB1*04:04 | | | | | 3.20 | 63.42 | | | | | | | | |
| | DRB1*04:05 | | | | | | | | | | | | | | |
| | DRB1*07:01 | | | | | 0.24 | 9.77 | | | | | | | | |
| | DRB1*08:04 | | | | | 0.87 | 34.82 | 0.20 | 18.68 | | | | | | |
| | DRB1*09:01 | | | | | 0.32 | 19.82 | | | | | | | | |
| | DRB1*10:01 | | | | | 8.60 | 48.63 | | | | | | | | |
| | DRB1*11:01 | | | | | 1.80 | 33.38 | 0.42 | 14.75 | | | | | | |
| | DRB1*11:02 | | | | | 0.76 | 19.66 | 0.99 | 22.00 | | | | | | |
| | DRB1*13:01 | | | | | 0.76 | 19.66 | 0.99 | 22.00 | | | | | | |
| | DRB1*13:02 | | | | | 2.80 | 41.66 | | | | | | | | |
| | DRB1*13:03 | | | | | 3.00 | 215.20 | 3.70 | 237.40 | | | | | | |
| | DRB1*14:01 | | | | | 0.31 | 41.15 | 1.70 | 82.44 | | | | | | |
| | DRB1*15:03 | | | | | 0.97 | 44.32 | | | | | | | | |
| | DRB3*01:01 | | | | | | | | | | | | | | |
| | DRB3*02:02 | | | | | 8.40 | 536.19 | | | | | | | | |
| | DRB3*03:01 | | | | | 3.10 | 11.83 | | | | | | | | |
| | DRB4*01:01 | | | 2.00 | 72.65 | 4.30 | 115.65 | 2.60 | 85.38 | | | | | | |
| | DRB5*01:01 | | | | | 2.90 | 41.78 | 7.60 | 95.93 | | | | | | |
| | DQA1*01:02/DQB1*03:19 | | | 2.40 | 253.82 | | | 8.70 | 443.50 | | | | | | |
| | DQA1*01:02/DQB1*04:02 | | | 8.60 | 642.33 | 7.70 | 616.85 | | | | | | | | |
| | DQA1*01:02/DQB1*05:01 | | | | | | | | | | | | | | |
| | DQA1*01:02/DQB1*06:02 | 2.70 | 110.03 | 0.93 | 57.84 | | | | | | | | | | |
| | DQA1*01:02/DQB1*06:09 | | | 6.00 | 282.61 | | | | | | | | | | |
| | DQA1*01:03/DQB1*05:01 | | | | | | | | | | | | | | |
| | DQA1*01:03/DQB1*06:02 | 4.10 | 432.55 | 1.70 | 238.02 | | | | | | | | | | |
| | DQA1*01:03/DQB1*06:03 | | | 0.62 | 285.16 | | | | | | | | | | |
| | DQA1*02:01/DQB1*02:02 | | | | | | | | | 0.15 | 224.69 | | | | |
| | DQA1*02:01/DQB1*04:02 | | | | | 3.70 | 209.62 | | | | | | | | |
| IGRA- | HLA-DRB1*07:01 | | | | | 0.24 | 9.77 | | | | | | | | |
| | HLA-DRB1*11:01 | | | | | 1.8 | 33.38 | 0.42 | 14.75 | | | | | | |
| | HLA-DRB1*13:01 | | | | | 0.76 | 19.66 | 0.99 | 22 | | | | | | |
| | HLA-DQA1*05:09/DQB1*02:02 | | | | | | | | | 0.13 | 91.03 | | | | |
| | HLA-DQA1*05:10/DQB1*02:02 | | | | | | | | | 0.13 | 91.03 | | | | |
| | HLA-DQA1*05:06/DQB1*02:02 | | | | | | | | | 0.13 | 91.03 | | | | |
| | HLA-DQA1*05:11/DQB1*02:02 | | | | | | | | | 0.13 | 91.03 | | | | |
| | HLA-DQA1*05:04/DQB1*02:02 | | | | | | | | | 0.13 | 91.03 | | | | |
| | HLA-DQA1*05:07/DQB1*02:02 | | | | | | | | | 0.13 | 91.03 | | | | |
| | HLA-DQA1*05:05/DQB1*02:02 | | | | | | | | | 0.13 | 91.03 | | | | |
| | HLA-DQA1*05:08/DQB1*02:02 | | | | | | | | | 0.13 | 91.03 | | | | |
| | HLA-DQA1*05:03/DQB1*02:02 | | | | | | | | | 0.13 | 91.03 | | | | |
| | HLA-DQA1*05:01/DQB1*02:02 | | | | | | | | | 0.13 | 91.03 | | | | |
| | HLA-DQA1*02:01/DQB1*02:02 | | | | | | | | | 0.15 | 224.69 | | | | |
| | HLA-DQA1*04:04/DQB1*02:02 | | | | | | | | | 0.16 | 86.89 | | | | |
| | HLA-DQA1*04:02/DQB1*02:02 | | | | | | | | | 0.16 | 86.89 | | | | |
| | HLA-DQA1*04:01/DQB1*02:02 | | | | | | | | | 0.16 | 86.89 | | | | |
| | HLA-DQA1*06:01/DQB1*02:02 | | | | | | | | | 0.26 | 234.66 | | | | |
| | HLA-DQA1*06:02/DQB1*02:02 | | | | | | | | | 0.26 | 234.66 | | | | |
| | HLA-DQA1*03:01/DQB1*02:02 | | | | | | | | | 0.28 | 659.16 | | | | |
| | HLA-DQA1*03:03/DQB1*02:02 | | | | | | | | | 0.28 | 659.16 | | | | |
| | HLA-DQA1*03:02/DQB1*02:02 | | | | | | | | | 0.28 | 659.16 | | | | |
| | HLA-DQA1*03:01/DQB1*03:19 | | | | | | | | | | | | | | |
| | HLA-DQA1*03:02/DQB1*03:19 | | | | | | | | | | | | | | |
| | HLA-DQA1*03:03/DQB1*03:19 | | | | | | | | | | | | | | |
| | HLA-DQA1*01:05/DQB1*03:19 | | | | | | | | | | | | | | |
| | HLA-DQA1*01:01/DQB1*03:19 | | | | | | | | | | | | | | |
| | HLA-DQA1*01:04/DQB1*03:19 | | | | | | | | | | | | | | |
| | HLA-DQA1*01:07/DQB1*03:19 | | | | | | | | | | | | | | |
| | HLA-DQA1*04:01/DQB1*03:19 | | | | | | | | | | | | | | |
| | HLA-DQA1*04:02/DQB1*03:19 | | | | | | | | | | | | | | |
| | HLA-DQA1*04:04/DQB1*03:19 | | | | | | | | | | | | | | |
| | HLA-DQA1*05:04/DQB1*03:19 | | | | | | | | | | | | | | |
| | HLA-DQA1*05:11/DQB1*03:19 | | | | | | | | | | | | | | |
| | HLA-DQA1*05:05/DQB1*03:19 | | | | | | | | | | | | | | |
| | HLA-DQA1*05:06/DQB1*03:19 | | | | | | | | | | | | | | |
| | HLA-DQA1*05:09/DQB1*03:19 | | | | | | | | | | | | | | |
| | HLA-DQA1*05:08/DQB1*03:19 | | | | | | | | | | | | | | |
| | HLA-DQA1*05:10/DQB1*03:19 | | | | | | | | | | | | | | |
| | HLA-DQA1*05:07/DQB1*03:19 | | | | | | | | | | | | | | |
| | HLA-DQA1*05:01/DQB1*03:19 | | | | | | | | | | | | | | |
| | HLA-DQA1*05:03/DQB1*03:19 | | | | | | | | | | | | | | |
| | HLA-DQA1*01:06/DQB1*03:19 | | | | | | | | | | | | | | |
| | HLA-DQA1*01:08/DQB1*03:19 | | | | | | | | | | | | | | |
| | HLA-DQA1*01:02/DQB1*03:19 | | | | | | | | | | | | | | |
| | HLA-DQA1*01:09/DQB1*03:19 | | | | | | | | | | | | | | |
| | HLA-DQA1*02:01/DQB1*03:19 | | | | | | | | | | | | | | |
| | HLA-DQA1*01:09/DQB1*06:03 | | | 0.36 | 159.61 | | | | | | | | | | |
| | HLA-DQA1*01:08/DQB1*06:03 | | | 0.36 | 159.61 | | | | | | | | | | |
| | HLA-DQA1*01:06/DQB1*06:03 | | | 0.36 | 159.61 | | | | | | | | | | |
| | HLA-DQA1*01:02/DQB1*06:03 | | | 0.36 | 159.61 | | | | | | | | | | |
| | HLA-DQA1*01:03/DQB1*06:03 | | | 0.62 | 285.16 | | | | | | | | | | |
| | HLA-DQA1*04:04/DQB1*06:03 | | | 1.5 | 745.89 | | | | | | | | | | |
| | HLA-DQA1*04:02/DQB1*06:03 | | | 1.5 | 745.89 | | | | | | | | | | |
| | HLA-DQA1*04:01/DQB1*06:03 | | | 1.5 | 745.89 | | | | | | | | | | |

| | HLA-Class II Alleles | EspF | | | | | | | | | | | |
|---|---|---|---|---|---|---|---|---|---|---|---|---|---|
| | | 15 | | 16 | | 17 | | 18 | | 19 | | 20 | |
| | | % Rank | IC50 | % Rank | IC50 | % Rank | IC50 | % Rank | IC50 | % Rank | IC50 | % Rank | IC50 |
| LTBI/IGRA+ | DRB1*01:02 | 2.30 | 40.29 | | | | | | | | | | |
| | DRB1*03:01 | | | | | 1.30 | 57.67 | | | | | | |
| | DRB1*04:01 | 7.70 | 172.07 | | | | | 5.90 | 499.20 | | | | |
| | DRB1*04:04 | 5.10 | 89.75 | | | | | 3.40 | 258.92 | | | | |
| | DRB1*04:05 | 4.70 | 118.62 | | | | | | | | | | |
| | DRB1*07:01 | 8.40 | 94.06 | | | | | | | | | | |
| | DRB1*08:04 | 5.60 | 97.61 | | | | | | | | | | |
| | DRB1*09:01 | 6.80 | 98.50 | | | | | | | | | | |
| | DRB1*10:01 | 0.65 | 12.52 | | | | | | | | | | |
| | DRB1*11:01 | 3.60 | 61.17 | | | | | | | | | | |
| | DRB1*11:02 | | | | | | | | | | | | |
| | DRB1*13:01 | | | | | | | | | | | | |
| | DRB1*13:02 | 9.20 | 132.42 | | | | | | | | | | |
| | DRB1*13:03 | 7.30 | 363.95 | | | | | | | | | | |
| | DRB1*14:01 | 4.30 | 135.33 | | | | | | | | | | |
| | DRB1*15:03 | 5.40 | 104.40 | | | | | | | | | | |
| | DRB3*01:01 | | | | | | | | | | | | |
| | DRB3*02:02 | | | | | | | | | | | | |
| | DRB3*03:01 | 9.80 | 37.12 | | | | | | | | | | |
| | DRB4*01:01 | 5.30 | 130.79 | | | | | | | | | | |
| | DRB5*01:01 | 2.20 | 33.56 | | | | | | | | | | |
| | DQA1*01:02/DQB1*03:19 | | | | | | | 7.60 | 770.79 | | | | |
| | DQA1*01:02/DQB1*04:02 | | | | | | | | | | | | |
| | DQA1*01:02/DQB1*05:01 | 3.60 | 59.17 | 8.70 | 91.73 | | | | | | | | |
| | DQA1*01:02/DQB1*06:02 | | | | | | | | | | | | |
| | DQA1*01:02/DQB1*06:09 | 6.30 | 288.00 | | | | | | | | | | |
| | DQA1*01:03/DQB1*05:01 | 3.70 | 177.19 | | | | | | | | | | |
| | DQA1*01:03/DQB1*06:02 | | | | | | | | | | | | |
| | DQA1*01:03/DQB1*06:03 | | | | | | | | | | | | |
| | DQA1*02:01/DQB1*02:02 | | | | | | | | | | | | |
| | DQA1*02:01/DQB1*04:02 | | | | | | | | | | | | |
| IGRA- | HLA-DRB1*07:01 | | | | | | | | | | | | |
| | HLA-DRB1*11:01 | | | | | | | | | | | | |
| | HLA-DRB1*13:01 | | | | | | | | | | | | |
| | HLA-DQA1*05:09/DQB1*02:02 | | | | | | | | | | | | |
| | HLA-DQA1*05:10/DQB1*02:02 | | | | | | | | | | | | |
| | HLA-DQA1*05:06/DQB1*02:02 | | | | | | | | | | | | |
| | HLA-DQA1*05:11/DQB1*02:02 | | | | | | | | | | | | |
| | HLA-DQA1*05:04/DQB1*02:02 | | | | | | | | | | | | |
| | HLA-DQA1*05:07/DQB1*02:02 | | | | | | | | | | | | |
| | HLA-DQA1*05:05/DQB1*02:02 | | | | | | | | | | | | |
| | HLA-DQA1*05:08/DQB1*02:02 | | | | | | | | | | | | |
| | HLA-DQA1*05:03/DQB1*02:02 | | | | | | | | | | | | |
| | HLA-DQA1*05:01/DQB1*02:02 | | | | | | | | | | | | |
| | HLA-DQA1*02:01/DQB1*02:02 | | | | | | | | | | | | |
| | HLA-DQA1*04:04/DQB1*02:02 | | | | | | | | | | | | |
| | HLA-DQA1*04:02/DQB1*02:02 | | | | | | | | | | | | |
| | HLA-DQA1*04:01/DQB1*02:02 | | | | | | | | | | | | |
| | HLA-DQA1*06:01/DQB1*02:02 | | | | | | | | | | | | |
| | HLA-DQA1*06:02/DQB1*02:02 | | | | | | | | | | | | |
| | HLA-DQA1*03:01/DQB1*02:02 | | | | | | | | | | | | |
| | HLA-DQA1*03:03/DQB1*02:02 | | | | | | | | | | | | |
| | HLA-DQA1*03:02/DQB1*02:02 | | | | | | | | | | | | |
| | HLA-DQA1*03:01/DQB1*03:19 | | | | | | | | | | | | |
| | HLA-DQA1*03:02/DQB1*03:19 | | | | | | | | | | | | |
| | HLA-DQA1*03:03/DQB1*03:19 | | | | | | | | | | | | |
| | HLA-DQA1*01:05/DQB1*03:19 | | | | | | | | | | | | |
| | HLA-DQA1*01:01/DQB1*03:19 | | | | | | | | | | | | |
| | HLA-DQA1*01:04/DQB1*03:19 | | | | | | | | | | | | |
| | HLA-DQA1*01:07/DQB1*03:19 | | | | | | | | | | | | |
| | HLA-DQA1*04:01/DQB1*03:19 | | | | | | | | | | | | |
| | HLA-DQA1*04:02/DQB1*03:19 | | | | | | | | | | | | |
| | HLA-DQA1*04:04/DQB1*03:19 | | | | | | | | | | | | |
| | HLA-DQA1*05:04/DQB1*03:19 | | | | | | | | | | | | |
| | HLA-DQA1*05:11/DQB1*03:19 | | | | | | | | | | | | |
| | HLA-DQA1*05:05/DQB1*03:19 | | | | | | | | | | | | |
| | HLA-DQA1*05:06/DQB1*03:19 | | | | | | | | | | | | |
| | HLA-DQA1*05:09/DQB1*03:19 | | | | | | | | | | | | |
| | HLA-DQA1*05:08/DQB1*03:19 | | | | | | | | | | | | |
| | HLA-DQA1*05:10/DQB1*03:19 | | | | | | | | | | | | |
| | HLA-DQA1*05:07/DQB1*03:19 | | | | | | | | | | | | |
| | HLA-DQA1*05:01/DQB1*03:19 | | | | | | | | | | | | |
| | HLA-DQA1*05:03/DQB1*03:19 | | | | | | | | | | | | |
| | HLA-DQA1*01:06/DQB1*03:19 | | | | | | | | | | | | |
| | HLA-DQA1*01:08/DQB1*03:19 | | | | | | | | | | | | |
| | HLA-DQA1*01:02/DQB1*03:19 | | | | | | | | | | | | |
| | HLA-DQA1*01:09/DQB1*03:19 | | | | | | | | | | | | |
| | HLA-DQA1*02:01/DQB1*03:19 | | | | | | | | | | | 1.9 | 186.07 |
| | HLA-DQA1*01:09/DQB1*06:03 | | | | | | | | | | | | |
| | HLA-DQA1*01:08/DQB1*06:03 | | | | | | | | | | | | |
| | HLA-DQA1*01:06/DQB1*06:03 | | | | | | | | | | | | |
| | HLA-DQA1*01:02/DQB1*06:03 | | | | | | | | | | | | |
| | HLA-DQA1*01:03/DQB1*06:03 | | | | | | | | | | | | |
| | HLA-DQA1*04:04/DQB1*06:03 | | | | | | | | | | | | |
| | HLA-DQA1*04:02/DQB1*06:03 | | | | | | | | | | | | |
| | HLA-DQA1*04:01/DQB1*06:03 | | | | | | | | | | | | |

| | HLA-Class II Alleles | Rv2348-B | | | | | | | | | | | | | | | | | |
|---|---|---|---|---|---|---|---|---|---|---|---|---|---|---|---|---|---|---|---|
| | | 21 | | 22 | | 23 | | 24 | | 25 | | 26 | | 27 | | 28 | | 29 | |
| | | % Rank | IC50 | % Rank | IC50 | % Rank | IC50 | % Rank | IC50 | % Rank | IC50 | % Rank | IC50 | % Rank | IC50 | % Rank | IC50 | % Rank | IC50 |
| LTBI/IGRA+ | DRB1*01:02 | | | | | | | | | | | | | | | | | | |
| | DRB1*03:01 | | | | | | | | | | | 8.80 | 421.64 | | | | | | |
| | DRB1*04:01 | | | | | | | | | | | | | | | | | | |
| | DRB1*04:04 | | | | | | | | | | | | | | | | | | |
| | DRB1*04:05 | | | | | | | | | | | | | | | | | | |
| | DRB1*07:01 | | | | | | | | | | | | | | | | | | |
| | DRB1*08:04 | | | | | | | | | | | | | | | | | | |
| | DRB1*09:01 | | | | | | | | | | | | | | | | | | |
| | DRB1*10:01 | | | | | | | | | | | | | | | | | | |
| | DRB1*11:01 | | | | | | | | | | | | | | | | | | |
| | DRB1*11:02 | | | | | | | | | | | | | | | | | | |
| | DRB1*13:01 | | | | | | | | | | | | | | | | | | |
| | DRB1*13:02 | | | | | | | | | | | | | | | | | | |
| | DRB1*13:03 | | | | | | | | | | | | | | | | | | |
| | DRB1*14:01 | | | | | | | | | | | | | | | | | | |
| | DRB1*15:03 | | | | | | | | | | | | | | | | | | |
| | DRB3*01:01 | | | | | | | | | | | 5.90 | 290.59 | | | | | | |
| | DRB3*02:02 | | | | | | | | | | | | | | | | | | |
| | DRB3*03:01 | | | | | | | | | | | | | | | | | | |
| | DRB4*01:01 | | | | | | | | | | | | | | | | | | |
| | DRB5*01:01 | | | | | | | | | | | | | | | | | | |
| | DQA1*01:02/DQB1*03:19 | 1.60 | 219.18 | | | | | | | | | | | | | | | 6.00 | 379.03 |
| | DQA1*01:02/DQB1*04:02 | | | | | | | | | | | | | | | | | | |
| | DQA1*01:02/DQB1*05:01 | | | | | | | | | | | | | | | | | | |
| | DQA1*01:02/DQB1*06:02 | 7.80 | 265.63 | | | | | | | | | | | | | | | | |
| | DQA1*01:02/DQB1*06:09 | | | | | | | | | | | | | | | | | | |
| | DQA1*01:03/DQB1*05:01 | | | | | | | | | | | | | | | | | | |
| | DQA1*01:03/DQB1*06:02 | | | | | | | | | | | | | | | | | | |
| | DQA1*01:03/DQB1*06:03 | | | | | | | | | | | | | | | | | | |
| | DQA1*02:01/DQB1*02:02 | | | | | | | | | | | | | | | | | | |
| | DQA1*02:01/DQB1*04:02 | | | | | | | | | 2.70 | 565.44 | | | | | | | | |
| IGRA- | HLA-DRB1*07:01 | | | | | | | | | | | | | | | | | | |
| | HLA-DRB1*11:01 | | | | | | | | | | | | | | | | | | |
| | HLA-DRB1*13:01 | | | | | | | | | | | | | | | | | | |
| | HLA-DQA1*05:09/DQB1*02:02 | | | | | | | | | | | | | | | | | | |
| | HLA-DQA1*05:10/DQB1*02:02 | | | | | | | | | | | | | | | | | | |
| | HLA-DQA1*05:06/DQB1*02:02 | | | | | | | | | | | | | | | | | | |
| | HLA-DQA1*05:11/DQB1*02:02 | | | | | | | | | | | | | | | | | | |
| | HLA-DQA1*05:04/DQB1*02:02 | | | | | | | | | | | | | | | | | | |
| | HLA-DQA1*05:07/DQB1*02:02 | | | | | | | | | | | | | | | | | | |
| | HLA-DQA1*05:05/DQB1*02:02 | | | | | | | | | | | | | | | | | | |
| | HLA-DQA1*05:08/DQB1*02:02 | | | | | | | | | | | | | | | | | | |
| | HLA-DQA1*05:03/DQB1*02:02 | | | | | | | | | | | | | | | | | | |
| | HLA-DQA1*05:01/DQB1*02:02 | | | | | | | | | | | | | | | | | | |
| | HLA-DQA1*02:01/DQB1*02:02 | | | | | | | | | | | | | | | | | | |
| | HLA-DQA1*04:04/DQB1*02:02 | | | | | | | | | | | | | | | | | | |
| | HLA-DQA1*04:02/DQB1*02:02 | | | | | | | | | | | | | | | | | | |
| | HLA-DQA1*04:01/DQB1*02:02 | | | | | | | | | | | | | | | | | | |
| | HLA-DQA1*06:01/DQB1*02:02 | | | | | | | | | | | | | | | | | | |
| | HLA-DQA1*06:02/DQB1*02:02 | | | | | | | | | | | | | | | | | | |
| | HLA-DQA1*03:01/DQB1*02:02 | | | | | | | | | | | | | | | | | | |
| | HLA-DQA1*03:03/DQB1*02:02 | | | | | | | | | | | | | | | | | | |
| | HLA-DQA1*03:02/DQB1*02:02 | | | | | | | | | | | | | | | | | | |
| | HLA-DQA1*03:01/DQB1*03:19 | 0.73 | 78.99 | | | | | | | | | | | | | | | | |
| | HLA-DQA1*03:02/DQB1*03:19 | 0.73 | 78.99 | | | | | | | | | | | | | | | | |
| | HLA-DQA1*03:03/DQB1*03:19 | 0.73 | 78.99 | | | | | | | | | | | | | | | | |
| | HLA-DQA1*01:05/DQB1*03:19 | 0.8 | 380.84 | | | | | | | | | | | | | | | | |
| | HLA-DQA1*01:01/DQB1*03:19 | 0.8 | 380.84 | | | | | | | | | | | | | | | | |
| | HLA-DQA1*01:04/DQB1*03:19 | 0.8 | 380.84 | | | | | | | | | | | | | | | | |
| | HLA-DQA1*01:07/DQB1*03:19 | 0.8 | 380.84 | | | | | | | | | | | | | | | | |
| | HLA-DQA1*04:01/DQB1*03:19 | 1.5 | 28.35 | | | | | | | | | | | | | | | | |
| | HLA-DQA1*04:02/DQB1*03:19 | 1.5 | 28.35 | | | | | | | | | | | | | | | | |
| | HLA-DQA1*04:04/DQB1*03:19 | 1.5 | 28.35 | | | | | | | | | | | | | | | | |
| | HLA-DQA1*05:04/DQB1*03:19 | 1.6 | 33.43 | | | | | | | | | | | | | | | | |
| | HLA-DQA1*05:11/DQB1*03:19 | 1.6 | 33.43 | | | | | | | | | | | | | | | | |
| | HLA-DQA1*05:05/DQB1*03:19 | 1.6 | 33.43 | | | | | | | | | | | | | | | | |
| | HLA-DQA1*05:06/DQB1*03:19 | 1.6 | 33.43 | | | | | | | | | | | | | | | | |
| | HLA-DQA1*05:09/DQB1*03:19 | 1.6 | 33.43 | | | | | | | | | | | | | | | | |
| | HLA-DQA1*05:08/DQB1*03:19 | 1.6 | 33.43 | | | | | | | | | | | | | | | | |
| | HLA-DQA1*05:10/DQB1*03:19 | 1.6 | 33.43 | | | | | | | | | | | | | | | | |
| | HLA-DQA1*05:07/DQB1*03:19 | 1.6 | 33.43 | | | | | | | | | | | | | | | | |
| | HLA-DQA1*05:01/DQB1*03:19 | 1.6 | 33.43 | | | | | | | | | | | | | | | | |
| | HLA-DQA1*05:03/DQB1*03:19 | 1.6 | 33.43 | | | | | | | | | | | | | | | | |
| | HLA-DQA1*01:06/DQB1*03:19 | 1.6 | 219.18 | | | | | | | | | | | | | | | | |
| | HLA-DQA1*01:08/DQB1*03:19 | 1.6 | 219.18 | | | | | | | | | | | | | | | | |
| | HLA-DQA1*01:02/DQB1*03:19 | 1.6 | 219.18 | | | | | | | | | | | | | | | | |
| | HLA-DQA1*01:09/DQB1*03:19 | 1.6 | 219.18 | | | | | | | | | | | | | | | | |
| | HLA-DQA1*02:01/DQB1*03:19 | | | | | | | | | | | | | | | | | | |
| | HLA-DQA1*01:09/DQB1*06:03 | | | | | | | | | | | | | | | | | | |
| | HLA-DQA1*01:08/DQB1*06:03 | | | | | | | | | | | | | | | | | | |
| | HLA-DQA1*01:06/DQB1*06:03 | | | | | | | | | | | | | | | | | | |
| | HLA-DQA1*01:02/DQB1*06:03 | | | | | | | | | | | | | | | | | | |
| | HLA-DQA1*01:03/DQB1*06:03 | | | | | | | | | | | | | | | | | | |
| | HLA-DQA1*04:04/DQB1*06:03 | | | | | | | | | | | | | | | | | | |
| | HLA-DQA1*04:02/DQB1*06:03 | | | | | | | | | | | | | | | | | | |
| | HLA-DQA1*04:01/DQB1*06:03 | | | | | | | | | | | | | | | | | | |

**Supplementary Figure S4. MHC-II peptide binding predictions of EspC (sequence 1-14), EspF (sequence 15-20) and Rv2348-B (sequence 21-29) in IGRA+ (blue) and – (red) participants using NetMHCIIpan 4.1 BA as a prediction method. A threshold percentile rank of 10% or lower and binding affinity (IC50) of 1000nM or lower was applied.**

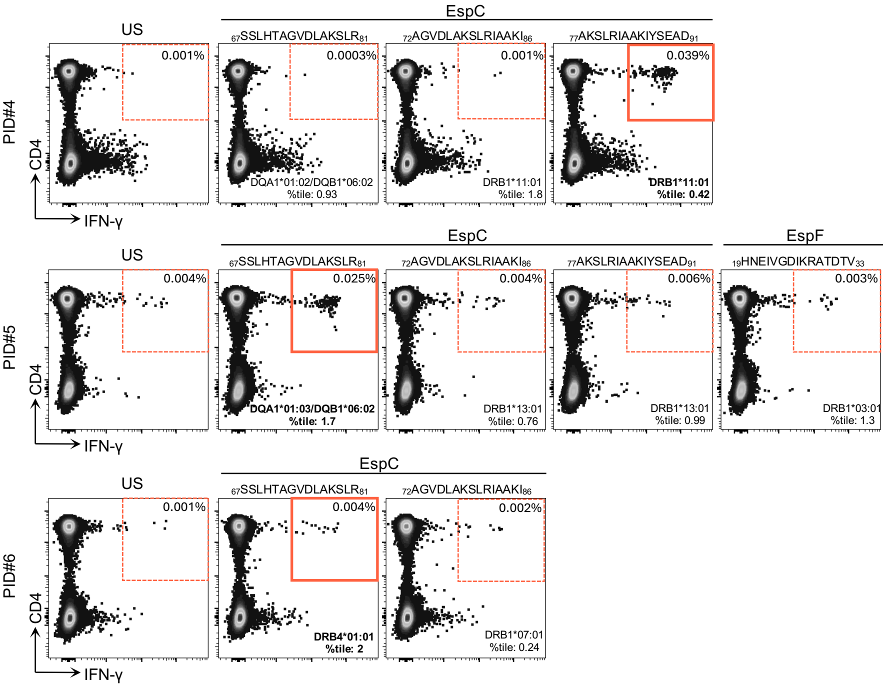


**Supplementary Figure S5. Flow cytometry plots depicting confirmed $CD4^+$ $IFN\text{-}\gamma^+$ T cell responses after stimulation with individual peptides in remaining three IGRA+ participants.** Amino acid sequence and protein of origin for each peptide are indicated above each plot. Solid line boxes indicate experimentally confirmed reactive peptides and their predicted restricting alleles and percentile ranks are indicated in bold.
